# Trends and multilevel determinants of infertility among married women in Ethiopia using the demographic approach: Ethiopian Demographic and Health Survey 2000-20024/25

**DOI:** 10.64898/2026.12.01.26369411

**Authors:** Degemu Sahlu, Delayehu Bekele, Samson Gebremedhin, Wubegzier Mekonnen

## Abstract

**Background:** Infertility is one of the most important worldwide public health problems. In Africa, the situation is even more pronounced, with one in four women experiencing infertility. Though biological factors mainly cause infertility, underlying contextual factors are also important predictors of infertility and these factors are inadequately studied in low-income countries.

**Objective:** This study aimed to examine trends in infertility and its multi-level determinants in Ethiopia from 2000 to 2025.

**Methods:** The study used a standard demographic approach and five rounds of Ethiopian Demographic and Health Survey datasets from 2000 to 2024/25. We did not include mini-Demographic and Health Survey in this analysis. We included a sample size of 42,557 women aged 20-49 years for analysis of primary infertility and 38,599 for secondary infertility. We pooled five rounds of survey data to identify factors associated with infertility. A multilevel logistic regression model was used to identify individual and community -level factors associated with infertility. The Mann -Kendall test was used to identify the trend of infertility.

**Results:** The prevalence of primary infertility was fluctuated between 2.7% (95% CI=2.3-3.1) in 2000 to 1.6% (95% CI=1.4-1.9) in 2024/25. Secondary infertility prevalence was range from 12.2% (95% CI=11.4-13) in 2000 to 18.8% (95% CI=18.1-19.6) in 2024/25. The pooled prevalence of infertility based on five rounds of surveys was 6.6% (95% CI: 4.3-8.9). The Mann-Kendall test did not identify a monotonic trend of primary (τ = −0.8, P = 0.09) and secondary infertility (τ = 0.2, P =0.8). Primary infertility was significantly associated with factors, including women’s age >=25 (AOR =0.3, 95% CI=0.2-0.6), history of pregnancy termination (AOR= 1.5, 95% CI=1.2-1.8), and residence (AOR =0.7,95% CI=0.5-0.9). Secondary infertility was significantly associated with women’s age(AOR=5.4,95%CI=3.5-8.3), husband’s age (AOR=1.9,95%CI=3.5-8.3), body mass index (AOR= 0.8, 95% CI=0.6-0.9), pregnancy termination (AOR =1.8, 95% CI=1.5-2.1), Co-wives( AOR **=**1.3, 95% CI=1.1-1.5), and region (AOR =19, 95% CI= 10.9-33.1).

**Conclusion:** Primary infertility prevalence has shown a non-significant decline, while secondary infertility prevalence has shown a non-significant increment over the past 25 years. Primary infertility is lower in 2024 compared to 2000, while secondary infertility is not showing a significant difference. The pooled prevalence of infertility in this study is comparable with that in Sub-Saharan region. Both types infertility varies by individual and community characteristics.

## Introduction

Infertility is broadly defined as the inability of sexually active couples to conceive naturally after at least a year of regular, unprotected sexual activity. It can be classified as primary, which refers to the lifetime absence of conception, or secondary, which occurs after a previous successful conception [1]. From a demographic perspective, it is important to understand the magnitude, distribution and trend of infertility at the population level. Primary infertility is defined as the absence of a live birth for women who have been in a union for at least 5 years without using contraception and express a desire for a child. Whereas secondary infertility is defined as the absence of a live birth for women who have been in a union for at least 5 years since their last live birth, during which time they have not used any contraception and express a desire for a child [2]. This demographic approach provides a more stable and conservative prevalence of infertility. Infertility represents an important worldwide reproductive and public health problem which affects both males and females, but is often ignored in the context of health issues [3–6].

Globally, infertility affects nearly one in six people of reproductive age, which is estimated to impact about 48 to 180 million couples [1, 7]. This is further illustrated by the period and lifetime prevalence of infertility from 1990-2021 among couples worldwide, which were 12.6% and 17.5%, respectively [1]. Furthermore, the global burden of disease among 195 countries from 1990 to 2017 also indicate that the trend of infertility is rising, and women are more likely than males, with the age-standardized prevalence rising by about 0.4% and 0.3% yearly, respectively [8] . In Africa the situation is more pronounced, with a pooled prevalence of both primary and secondary infertility of about 50% [9], and the pooled prevalence of overall infertility of 17% in Sub-Saharan Africa [10]. Marked regional variation in the trend of infertility exists ; for instance, in Burkina Faso it has increased, with the prevalence rate varying form 2.75% in 2011 to 4.6% in 2020 [11]. On the other hand, in Uganda the trend of primary infertility has dropped and the trend of secondary infertility remains almost the same over the three surveys [12].

The increasing prevalence and diverse trends of infertility can be due to different factors, and differ within and across countries [13] . So, context-specific evidence is a vital first step in preventing and treating infertility. The causes of infertility broadly labeled as female factors account for 40%, and male factors account for 30% [9, 14]. The female factors include tubal disorder, uterine disorder, disorder of ovaries, abnormality of chromosomes, and endocrine disorder. Ovulatory disorders are a major female cause, accounting for 30%–40%. On the other hand, male factors include obstruction of the reproductive tract, hormonal disorder, testicular failure, abnormal sperm function, and quality [9, 14] . Furthermore, about 20-30% of causes of infertility are unexplained or due to both couples [14, 15]. Infertility is not only influenced by biological factors, but it is also associated with individual factors like sociodemographic and household-related behavioral factors [16–18] and community-level factors like region and residences [1, 12, 19].

Given the above statistics, it is important to consider that infertility is not only biological issue; it is also a medical, economic and psychosocial problem affecting individuals, families and communities [8, 12]. According to a Centers for Disease Control and Prevention(CDC) report, infertility is more than a quality-of-life issue with considerable public health consequences, including psychological distress, social stigmatization and economic strain [19] . Recently, a World Health Organization(WHO) report found that 36% of those with infertility have been exposed to intimate partner violence globally [6]. In Africa, infertile couples are confronted with social discrimination and stigmatization which may lead to psychological disorders [20–23]. This issue is particularly pronounced in Sub-Saharan African countries where infertility is highly gendered, and women are thought to be responsible for infertility even though it has been medically proven that a male partner can be infertile [24, 25]. In Ethiopia, the prevalence of psychological stress related to infertility is very high [26] and it causes social and cultural challenges [27, 28].

The high burden of infertility especially in Low- and Middle-Income Countries (LMIC) is due to several factors, primarily poor access to infertility services and poor management of infectious diseases, among other risk factors [14, 27]. According to a WHO report , a high rate of infertility in LMICs is due to poor access to infertility services, mainly Assisted Reproductive Technology [14]. Infertility prevention and treatments are also not well addressed and are a neglected component of sexual and reproductive health services, yet their impacts are devastating [28]. But currently, there is a pressing need to include infertility in global reproductive health services [29]. The World Health Organization has long supported promoting fertility care in order to address the avoidable causes of infertility and early detection of reproductive issues. This includes research on global infertility, facilitating policy dialogue, and developing guidelines [30] .Tackling infertility is also vital for the highest attainable standard of health, and the ability to decide on one’s children, which helps to meet Sustainable Development Goals 3 and 5 [1].

Numerous countries have reported their population-based or survey-based results of infertility studies [3, 12, 31]. But context-specific studies for effective infertility policy need a detailed understanding of trends and associated factors [12, 32, 33]. In Ethiopia, several studies have assessed the prevalence of infertility [17, 34, 35] with several limitations, including not using a standard set of questionnaires, depending on small sample sizes, failing to consider all parts of Ethiopia, lack of detailed methodological and analytical information, and not clearly defining the numerator and denominator. Using a demographic approach or a five-year exposure time is recommended to decrease misclassification of fertile unions as infertile and is suitable for trend studies in population [2]. The existing evidence on the prevalence of infertility in Ethiopia based on similar estimation methods was also contradictory [34, 36–38] and no trend study uses the nationwide EDHS from 2000-2024/25. This study aims to assess the trends and multilevel determinants of primary, secondary, and overall infertility among married women aged 20-49 years using the demographic approach in Ethiopia.

Infertility trend analysis aids in identifying disease patterns, enhancing fair access to fertility treatment services, creating evidence-based policy, and reducing the negative effects of infertility. The Ministry of Health will be able to incorporate infertility treatment into its current primary care and health extension initiatives with the help of this study.

## Methods

### Study design and Setting

A repeated cross-sectional study design using five rounds of Ethiopian Demographic and Health Surveys (EDHS) 2000-2024/25 was utilized. The mini-Demographic and Health Survey did not provide information to assess infertility, so we did not include it in our analysis. Ethiopia is the second most populous country in Africa and has been re-delineated into twelve regional states and two city administrations [39]. However, this study used the previous regional classification of nine regions and two city administrations to make regions comparable across survey rounds. According to the United Nations World Population Projection, the total population of Ethiopia in 2026 is 138,902,184 [40].

### Sampling methods

The Demographic and Health Survey (DHS) has been conducted in Ethiopia approximately every five years using a multistage cluster sampling design in 9 regions and two administrative cities ensuring that the sample represents the national and regional population. Stratified two-stage sampling techniques were used to select the participants. Each region was divided into urban and rural. A comprehensive list of clusters was created using a sampling frame, and to guaranty sample representativeness, the clusters were stratified. Clusters were selected at random using probability proportionate to sample size, and households were selected at random from the selected clusters. Women between the ages of 15 and 49 were interviewed from the selected households. The sampling methods of EDHS, 2000 [41], 2005 [42] ,2011 [43],2016 [44] and 2024 [45] was available in each survey report.

### Data source and population

Secondary data from the 2000 to 2024/25 Ethiopian Demographic and Health Survey (EDHS) was used for the study which is available on the DHS website. The data were retrieved from the MEASURE DHS program’s official database website (https://www.dhsprogram.com). The individual women’s survey (IR file) from 2000 to 2024/25 in Stata format was used for analysis.

Married women between the ages of 15 and 49 were used as the study population for the Demographic and Health Survey. The study population for this study consisted of married Ethiopian women between the ages of 20 and 49 who participated in the five surveys. The demographic definition of an individual’s reproductive lifespan and their ability to make decisions about family planning and fertility is the basis for the selection of the 20–49 age range. Women who were not married or had been married for less than five years were not eligible for primary infertility. Women who were not married, had been married for less than five years, had never given birth, or had given birth to their first child within five years were not eligible for secondary infertility. For the analysis of primary infertility, we used a sample size of 42,557 women between the ages of 20 and 49, and for secondary infertility, 38,599 women between the ages of 20 and 49.

### Variables and Measurement

The dependent variables in this study are infertility, which includes primary infertility labeled (Yes, No) and secondary infertility labeled as (Yes, No). To construct the dependent variable, different variables in the EDHS are used which grouped as measures of cumulative and recent births, which include total children ever born and births in the last five years; exposure and timing variables include age at first birth, current marital status, and cohabitation duration; proximal determinants, which include current contraceptive method; and behavioral context includes desire for more children.

A demographic approach was used to measure both primary and secondary infertility. Based on the demographic definition infertility is defined using self-reported data regarding live births, family planning, the duration of union, and desire for a child. Union is defined as marriage or cohabitation, and desire for children is defined as wanting a child, undecided, or declared infertile[2].

Primary infertility is defined as the absence of a live birth for women who have been in a union for at least 5 years without using contraception and express a desire for a child. The prevalence of primary infertility was calculated by dividing the number of women aged 20-49 in infertile unions by the number of women in fertile and infertile unions A/A+B [2]. A flow chart for primary infertility was provided as supplementary data in the supplementary figure (S1: ).

Secondary infertility refers to the absence of a live birth for women who have been in a union for at least 5 years since their last live birth, during which time they have not used any contraceptives. The prevalence was calculated by dividing the number of women aged 20-49 in an infertile union divided by the combined number of women aged 20-49 A/A+B [2]. A flow chart for secondary infertility was provided as supplementary data in the supplementary figure (S2: ).

The independent variables in this study included both individual-level and community-level variables. The community-level variables include region, survey years, and residences. Previous regional classification of nine regions and two city administrations was used to make regions comparable across survey rounds. The four newly established regions in 2024/25(Sidama, South Ethiopia, South West Ethiopia and Central Ethiopia) were combined into the mother region, which is the Southern Nations, Nationalities, and Peoples Region (SNNPR).

The individual level variables included religion (Orthodox, Protestant, Muslem, and other), age group in years (20-24,25-29,30-34,35-39,40-44,45-49),husband age ( 20-29,30-39,40-49,50-59,60+),women educational level (no education, primary, secondary and higher), marital status ( married, living with partner), wealth terciles (low, middle and high) which derived from wealth quantile by combing poorest and poorer quantile formed the low wealth group, middle quantile formed middle wealth group and richer and richest quantile formed high wealth group, occupation ( currently working and currently not working), body mass index (underweight, normal weight, over weight and obese), media exposure ( exposed to media and not exposed to media) which incorporate listening radio, reading magazine and watching television, number of unions ( having had one union or more than one union), ever had terminated pregnancy(Yes, No), Sexual transmitted infection(Yes, No), heard about sexual transmitted disease (Yes, No) and having co-wive(Yes, No).

The variables in this study are categorized as individual level and community level which include geographic context, temporal dimension, sociodemographic factors, household factors, biological and behavioral factors (S3: ).

Data cleaning was done by inspecting the data set using statistical software and by initial exploratory data analysis. Identifying and managing the missing values, duplicates, outliers, and inconsistencies was assessed. The variable management was done by creating a new variable, recoding and labeling variable including, infertility, wealth tercile, media exposure, and age group. The data were declared as survey data with the “svyset” command before use. The transformation of the data was done by weighting using v005 which helps to account for the complex survey design to ensure representativeness. The dataset was pooled by combining the data from different rounds of the EDHS. Except for the 2000 EDHS, all the other surveys provide a wealth index. To calculate the wealth tercile for the 2000 EDHS, principal component analysis (PCA) was employed, taking into account household items (source of drinking water, type of toilet facility, asset variables, main floor material, main wall material and main roof material). Media exposure was constructed based on, watching television, listening to the radio, and reading newspapers. Data quality assurance for all EDHS is available in the respective EDHS report.

### Analysis of the data

We summarized the characteristics of the study population using different sociodemographic variables like age, occupation, education status, and economic status. The prevalence of primary and secondary infertility by each survey year was estimated using a demographic approach by creating two separate datasets because the analyses differed in definition, formula, and assumptions, particularly across all the denominator survey years. We calculated age-specific estimates for 5-year age groups from age 20 to 49 and age-standardized estimates with 95% confidence intervals (CIs). The descriptive statistics including summary indices, proportion, and frequency was used based on each weighted variable. For each series a simple linear regression model was fitted, treating infertility prevalence as dependent variable and the year as explanatory variable. To declare the existence of a monotonic trend we used the Mann-Kendell test for trend, and the significance level was set at a P-value of less than 0.05. Multilevel binary logistic regression was performed to measure the individual-level factors and unobserved community effects on infertility. We pooled the five rounds of demographic and health surveys data to identify multilevel determinants of infertility. Multilevel regression also estimates the standard error to allow for clustering of observations within units. The mathematical equation of the model was expressed as:

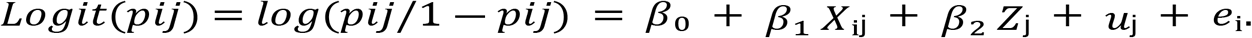

Where: Pᵢⱼ is the probability of infertility for woman i in community j, β₁ Xᵢⱼ represents individual-level predictors of infertility, β₂ Zⱼ represents community-level predictors, Uⱼ is the random effect (community-level error), eᵢⱼ is the individual-level error and pij/1-pij is odd of infertility.

Four weighted multilevel logistic regression models were used: model I (with no independent variables), model II (adjusted for individual-level variables only), model III (adjusted for community-level variables only), model IV (adjusted for both individual-level and community-level variables simultaneously), and one pooled final model. Multilevel logistic regression analysis was performed using variables with a p-value <0.2 in bivariate analysis, and multicollinearity was examined. The final fixed effect of the model was reported as the adjusted odd ratio (AOR). The independent effect of variables at the individual and community levels on infertility was examined using the final model. The model’s random effect was reported via the Intra-Class Correlation Coefficient (ICC). ICC calculated as: *σ*ᵤ² / (*σ*ᵤ² + *π*² / 3) , Where σᵤ² is the variance at community level, and π² / 3 is equal to 3.29.

The likelihood ratio test, the Bayesian information criterion (BIC), and the Akaike information criterion (AIC) were used to assess the model’s fitness. Each model’s AIC and BIC values were compared, and the model with the lowest value was thought to be most explanatory. The variance inflation factor [VIF] was used to assess multicollinearity. The cut-off point was set at Variance Inflation Factors [VIF] mean <5. Analysis was conducted using R v4.4 and STATA (Version 14; Stata Corp, College Station, TX). We ran a trend line using Microsoft Excel.

### Ethical considerations

Ethiopian demographic and health surveys were carried out with ethical approval from various agencies, such as the CDC, the Ethiopia Health and Nutrition Research Institute Review Board, and the ICF International review board. The MEASURE DHS program also provided a letter of approval for the use of data following submission, along with a summary of the proposal.

## Results

### Socio-demographic characteristics of the study participants

This study included a sample of women aged 20-49 in the Ethiopia Demographic and Health Survey (EDHS) of 2000, 2005, 2011, 2016, and 2024/25, comprising a total of 42,557 for primary infertility and 38,599 for secondary infertility. A higher number of participants were from the Amhara, Oromia, and SNNPR regions in the survey years from 2000 to 2024 for Amhara and Oromia and from 2000 to 2016 for Southern Nations, Nationalities, and Peoples Region. The percentage of the women lived in rural area range from 71% to 90 %. The majority of the participants were Orthodox by religion, and a higher percentage of women had no formal education. The age distribution indicated that young and old women comprised a smaller percentage, with higher rates observed in middle age, particularly those aged 25-39. The majority of women’s husbands in this study found in the age range between 30 to 49 years (Table 1).

**Table 1:**
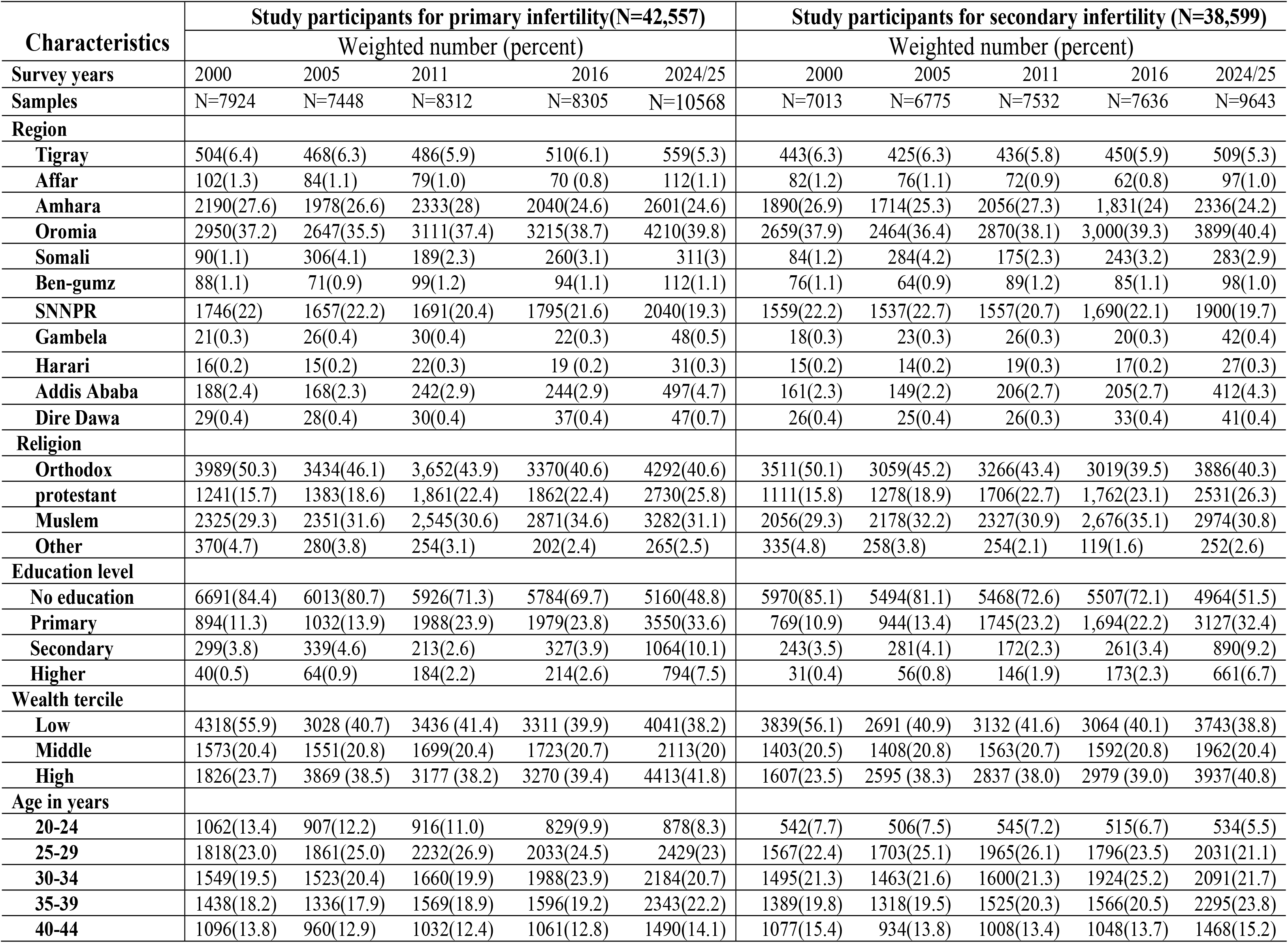
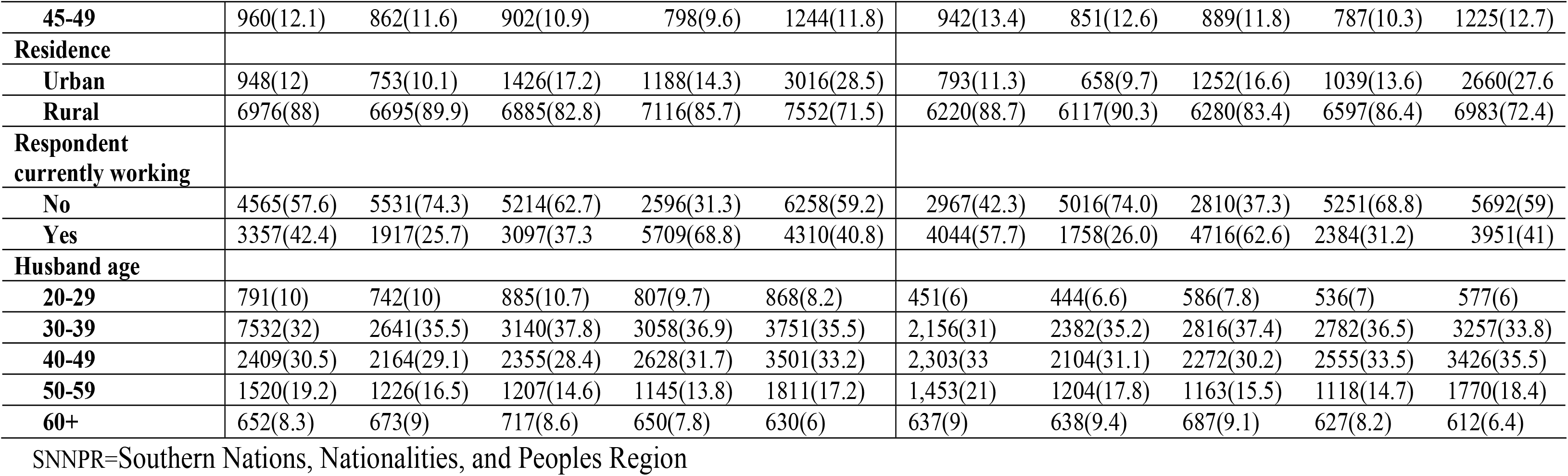
Sociodemographic characteristics of women aged 20-49 years in the Ethiopian Demographic and Health Survey, 2000-2024/25.

| **Characteristics** | **Study participants for primary infertility(N=42,557)** |  |  |  |  | **Study participants for secondary infertility (N=38,599)** |  |  |  |  |
|  | Weighted number (percent) |  |  |  |  | Weighted number (percent) |  |  |  |  |
| **Survey years** | 2000 | 2005 | 2011 | 2016 | 2024/25 | 2000 | 2005 | 2011 | 2016 | 2024/25 |
| **Samples** | N=7924 | N=7448 | N=8312 | N=8305 | N=10568 | N=7013 | N=6775 | N=7532 | N=7636 | N=9643 |
|---|---|---|---|---|---|---|---|---|---|---|
| **Region** |  |  |  |  |  |  |  |  |  |  |
| **Tigray** | 504(6.4) | 468(6.3) | 486(5.9) | 510(6.1) | 559(5.3) | 443(6.3) | 425(6.3) | 436(5.8) | 450(5.9) | 509(5.3) |
| **Affar** | 102(1.3) | 84(1.1) | 79(1.0) | 70 (0.8) | 112(1.1) | 82(1.2) | 76(1.1) | 72(0.9) | 62(0.8) | 97(1.0) |
| **Amhara** | 2190(27.6) | 1978(26.6) | 2333(28) | 2040(24.6) | 2601(24.6) | 1890(26.9) | 1714(25.3) | 2056(27.3) | 1,831(24) | 2336(24.2) |
| **Oromia** | 2950(37.2) | 2647(35.5) | 3111(37.4) | 3215(38.7) | 4210(39.8) | 2659(37.9) | 2464(36.4) | 2870(38.1) | 3,000(39.3) | 3899(40.4) |
| **Somali** | 90(1.1) | 306(4.1) | 189(2.3) | 260(3.1) | 311(3) | 84(1.2) | 284(4.2) | 175(2.3) | 243(3.2) | 283(2.9) |
| **Ben-gumz** | 88(1.1) | 71(0.9) | 99(1.2) | 94(1.1) | 112(1.1) | 76(1.1) | 64(0.9) | 89(1.2) | 85(1.1) | 98(1.0) |
| **SNNPR** | 1746(22) | 1657(22.2) | 1691(20.4) | 1795(21.6) | 2040(19.3) | 1559(22.2) | 1537(22.7) | 1557(20.7) | 1,690(22.1) | 1900(19.7) |
| **Gambela** | 21(0.3) | 26(0.4) | 30(0.4) | 22(0.3) | 48(0.5) | 18(0.3) | 23(0.3) | 26(0.3) | 20(0.3) | 42(0.4) |
| **Harari** | 16(0.2) | 15(0.2) | 22(0.3) | 19 (0.2) | 31(0.3) | 15(0.2) | 14(0.2) | 19(0.3) | 17(0.2) | 27(0.3) |
| **Addis Ababa** | 188(2.4) | 168(2.3) | 242(2.9) | 244(2.9) | 497(4.7) | 161(2.3) | 149(2.2) | 206(2.7) | 205(2.7) | 412(4.3) |
| **Dire Dawa** | 29(0.4) | 28(0.4) | 30(0.4) | 37(0.4) | 47(0.7) | 26(0.4) | 25(0.4) | 26(0.3) | 33(0.4) | 41(0.4) |
| **Religion** |  |  |  |  |  |  |  |  |  |  |
| **Orthodox** | 3989(50.3) | 3434(46.1) | 3,652(43.9) | 3370(40.6) | 4292(40.6) | 3511(50.1) | 3059(45.2) | 3266(43.4) | 3019(39.5) | 3886(40.3) |
| **protestant** | 1241(15.7) | 1383(18.6) | 1,861(22.4) | 1862(22.4) | 2730(25.8) | 1111(15.8) | 1278(18.9) | 1706(22.7) | 1,762(23.1) | 2531(26.3) |
| **Muslem** | 2325(29.3) | 2351(31.6) | 2,545(30.6) | 2871(34.6) | 3282(31.1) | 2056(29.3) | 2178(32.2) | 2327(30.9) | 2,676(35.1) | 2974(30.8) |
| **Other** | 370(4.7) | 280(3.8) | 254(3.1) | 202(2.4) | 265(2.5) | 335(4.8) | 258(3.8) | 254(2.1) | 119(1.6) | 252(2.6) |
| **Education level** |  |  |  |  |  |  |  |  |  |  |
| **No education** | 6691(84.4) | 6013(80.7) | 5926(71.3) | 5784(69.7) | 5160(48.8) | 5970(85.1) | 5494(81.1) | 5468(72.6) | 5507(72.1) | 4964(51.5) |
| **Primary** | 894(11.3) | 1032(13.9) | 1988(23.9) | 1979(23.8) | 3550(33.6) | 769(10.9) | 944(13.4) | 1745(23.2) | 1,694(22.2) | 3127(32.4) |
| **Secondary** | 299(3.8) | 339(4.6) | 213(2.6) | 327(3.9) | 1064(10.1) | 243(3.5) | 281(4.1) | 172(2.3) | 261(3.4) | 890(9.2) |
| **Higher** | 40(0.5) | 64(0.9) | 184(2.2) | 214(2.6) | 794(7.5) | 31(0.4) | 56(0.8) | 146(1.9) | 173(2.3) | 661(6.7) |
| **Wealth tercile** |  |  |  |  |  |  |  |  |  |  |
| **Low** | 4318(55.9) | 3028 (40.7) | 3436 (41.4) | 3311 (39.9) | 4041(38.2) | 3839(56.1) | 2691 (40.9) | 3132 (41.6) | 3064 (40.1) | 3743(38.8) |
| **Middle** | 1573(20.4) | 1551(20.8) | 1699(20.4) | 1723(20.7) | 2113(20) | 1403(20.5) | 1408(20.8) | 1563(20.7) | 1592(20.8) | 1962(20.4) |
| **High** | 1826(23.7) | 3869 (38.5) | 3177 (38.2) | 3270 (39.4) | 4413(41.8) | 1607(23.5) | 2595 (38.3) | 2837 (38.0) | 2979 (39.0) | 3937(40.8) |
| **Age in years** |  |  |  |  |  |  |  |  |  |  |
| **20-24** | 1062(13.4) | 907(12.2) | 916(11.0) | 829(9.9) | 878(8.3) | 542(7.7) | 506(7.5) | 545(7.2) | 515(6.7) | 534(5.5) |
| **25-29** | 1818(23.0) | 1861(25.0) | 2232(26.9) | 2033(24.5) | 2429(23) | 1567(22.4) | 1703(25.1) | 1965(26.1) | 1796(23.5) | 2031(21.1) |
| **30-34** | 1549(19.5) | 1523(20.4) | 1660(19.9) | 1988(23.9) | 2184(20.7) | 1495(21.3) | 1463(21.6) | 1600(21.3) | 1924(25.2) | 2091(21.7) |
| **35-39** | 1438(18.2) | 1336(17.9) | 1569(18.9) | 1596(19.2) | 2343(22.2) | 1389(19.8) | 1318(19.5) | 1525(20.3) | 1566(20.5) | 2295(23.8) |
| **40-44** | 1096(13.8) | 960(12.9) | 1032(12.4) | 1061(12.8) | 1490(14.1) | 1077(15.4) | 934(13.8) | 1008(13.4) | 1048(13.7) | 1468(15.2) |
| **45-49** | 960(12.1) | 862(11.6) | 902(10.9) | 798(9.6) | 1244(11.8) | 942(13.4) | 851(12.6) | 889(11.8) | 787(10.3) | 1225(12.7) |
| **Residence** |  |  |  |  |  |  |  |  |  |  |
| **Urban** | 948(12) | 753(10.1) | 1426(17.2) | 1188(14.3) | 3016(28.5) | 793(11.3) | 658(9.7) | 1252(16.6) | 1039(13.6) | 2660(27.6 |
| **Rural** | 6976(88) | 6695(89.9) | 6885(82.8) | 7116(85.7) | 7552(71.5) | 6220(88.7) | 6117(90.3) | 6280(83.4) | 6597(86.4) | 6983(72.4) |
| **Respondent currently working** |  |  |  |  |  |  |  |  |  |  |
| **No** | 4565(57.6) | 5531(74.3) | 5214(62.7) | 2596(31.3) | 6258(59.2) | 2967(42.3) | 5016(74.0) | 2810(37.3) | 5251(68.8) | 5692(59) |
| **Yes** | 3357(42.4) | 1917(25.7) | 3097(37.3 | 5709(68.8) | 4310(40.8) | 4044(57.7) | 1758(26.0) | 4716(62.6) | 2384(31.2) | 3951(41) |
| **Husband age** |  |  |  |  |  |  |  |  |  |  |
| **20-29** | 791(10) | 742(10) | 885(10.7) | 807(9.7) | 868(8.2) | 451(6) | 444(6.6) | 586(7.8) | 536(7) | 577(6) |
| **30-39** | 7532(32) | 2641(35.5) | 3140(37.8) | 3058(36.9) | 3751(35.5) | 2,156(31) | 2382(35.2) | 2816(37.4) | 2782(36.5) | 3257(33.8) |
| **40-49** | 2409(30.5) | 2164(29.1) | 2355(28.4) | 2628(31.7) | 3501(33.2) | 2,303(33 | 2104(31.1) | 2272(30.2) | 2555(33.5) | 3426(35.5) |
| **50-59** | 1520(19.2) | 1226(16.5) | 1207(14.6) | 1145(13.8) | 1811(17.2) | 1,453(21) | 1204(17.8) | 1163(15.5) | 1118(14.7) | 1770(18.4) |
| **60+** | 652(8.3) | 673(9) | 717(8.6) | 650(7.8) | 630(6) | 637(9) | 638(9.4) | 687(9.1) | 627(8.2) | 612(6.4) |

SNNPR=Southern Nations, Nationalities, and Peoples Region

Regarding marital status, nearly all participants were married, with only a small proportion living with a partner. The majority of the participants had normal body weight and involved in one marital union. Except for the survey year 2024, more than 90% of the participants were not exposed to media (Table 2).

**Table 2:** Reproductive and lifestyle characteristics of women in Ethiopia aged 20-49 years from EDHS 2000-2024/25.

| **Characteristics** | **Study participants for primary infertility (N=42,557)** |  |  |  |  | **Study participants for secondary infertility(N=38,599)** |  |  |  |  |
|  | Weighted number (percent) |  |  |  |  | Weighted number (percent) |  |  |  |  |
|  | 2000 | 2005 | 2011 | 2016 | 2024/25 | 2000 | 2005 | 2011 | 2016 | 2024/25 |
|---|---|---|---|---|---|---|---|---|---|---|
| **Overall Sample** | 7924 | 7448 | 8312 | 8305 | 10568 | 7013 | 6775 | 7532 | 7636 | 9643 |
| **Marital status** |  |  |  |  |  |  |  |  |  |  |
| **Married** | 7819(98.7) | 7355(98.8) | 7,791(93.7) | 8183(98.5) | 10312(97.6) | 6937(98.9) | 6691(98.8) | 7087(94.1) | 7533(98.7) | 9441(97.7) |
| **Living with partner** | 105(1.3) | 93(1.2) | 521(6.3) | 122(1.5) | 256(2.4) | 76(1.1) | 84(1.2) | 445(5.9) | 102(1.3) | 202(2.1) |
| **Body mass index** |  |  |  |  |  |  |  |  |  |  |
| **Under weight** | 2903(25) | 810(10.9) | 2085(25.8) | 1543(18.7) | 1100(10.4) | 1825(26.1) | 746(11.0) | 1678(22.3) | 1454(19.1) | 1000(10.4) |
| **Normal weight** | 8226(70.6) | 2512(33.8) | 5104(63.1) | 5820(70.3) | 3436(32.6) | 4915(70.2) | 2290(33.8) | 5197(69.1) | 5317(69.9) | 3122(32.5) |
| **Over weight** | 385(3.3) | 132(1.8) | 523(6.5) | 532(6.4) | 454(4.3) | 189(2.7) | 118(1.8) | 402(5.4) | 476(6.3) | 409(4.3) |
| **Obese** | 143(1.2) | 3989(53.6) | 375(4.6) | 381(4.6) | 5556(52.7) | 70(1.0) | 3617(53.4) | 246(3.3) | 361(4.7) | 5090(52.9) |
| **Media exposure** |  |  |  |  |  |  |  |  |  |  |
| **No** | 7715(97.4) | 7181(96.4) | 7791(93.7) | 7999(96.3) | 6163(58.3) | 6848(97.6) | 6549(96.7) | 7094(94.2) | 7362(96.4) | 5721(59.3) |
| **Yes** | 209(2.6) | 268(3.6) | 521(6.3) | 305(3.7) | 4405(41.7) | 165(2.4) | 227(3.3) | 438(5.8) | 273(3.6) | 3922(40.7) |
| **Number of unions** |  |  |  |  |  |  |  |  |  |  |
| **Once** | 4978(62.9) | 5436(73) | 6,123(73.7) | 6614(79.6) | 8801(83.3) | 4436(63.3) | 4958(73.2) | 5573(74) | 6108(80) | 8060(83.6) |
| **More than once** | 2941(37.1) | 2012(27) | 2,189(26.3) | 1691(20.4) | 1769(16.7) | 2571(36.7) | 1817(26.8) | 1956 (26) | 1527(20) | 1583(16.4) |
| **Ever had terminated pregnancy** |  |  |  |  |  |  |  |  |  |  |
| **No** | 6402(80.8) | 6665(89.4) | 7206(86.7) | 7311(88) | 8807(83.3) | 5635(80.4) | 6549(89.4) | 6505(86.4) | 669(87.7) | 8023(83.2) |
| **Yes** | 1522(19.2) | 781(10.5) | 1103(13.3) | 994(12) | 1761(16.7) | 1378(19.6) | 768(10.5) | 1027(13.6) | 939(12.3) | 1620(16.8) |
| **Heard about sexual transmit disease** |  |  |  |  |  |  |  |  |  |  |
| **No** | 702(8.9) | 734(9.9) | 274(3.3) | 578(6.9) | 335(3.2) | 610(8.7) | 663(9.8) | 232(3.1) | 660(9.4) | 306(3.2) |
| **Yes** | 7220(91.1) | 6,710(90.1) | 8033(96.7) | 7727(93. | 10233(96.8) | 6400(91.3) | 6108(90.1) | 7297(96.9) | 6377(90.6) | 9337(96.8) |
| **Co-wive** |  |  |  |  |  |  |  |  |  |  |
| **No** | 181(88.7) | 95(83.9) | 132(89.3) | 84(83.9) | 9531(90.2) | 708(78.8) | 523(84.3) | 663(85.5) | 624(85.4) | 8700(90.2) |
| **Yes** | 23(11.4) | 18(16.1) | 16(10.7) | 16(16.1) | 1036(9.8) | 191(21.2) | 98(15.8) | 112(14.5) | 107(14.6) | 943(9.8) |

### Trend of infertility

The prevalence of primary infertility was 2.7% (95% CI=2.3-3.1) ,1.9% (95% CI=1.7-2.3),1.8% (95% CI=1.6-2.2) ,1.3% (95% CI=1.1-1.6) and 1.6% (95% CI=1.4-1.9) in 2000 ,2005,2011,2016 and 2024/25 respectively. While secondary infertility prevalence was 14.8% (95% CI=14-15.7), 12.2% (95% CI=11.4-13),11.6% (95% CI=10.9-12.4),12.3% (95% CI=11.5-13.1), and 18.8% (95% CI=18.1-19.6) from 2000 to 2024/25 respectively. The overall prevalence of infertility in this study decreased from 17.5% (95% CI =16.3-18.8) in 2000 to 14.1% (95% CI=13-15.3) in 2005; it also decreased to 13.4% (95% CI= 12.5-14.6) in 2011 and to 13.6% (95% CI=12.5-14.6) in 2016; and then increased to 20.4% (95% CI=19.4-21.5) in 2024/25.

The pooled prevalence of infertility across five survey rounds was 6.61% (95% CI=4.34, 8.88), while the pooled prevalence of primary infertility was 1.8 (95% CI= 1.4-2.2). The pooled prevalence of secondary infertility was 11.5 (95% CI= 9.4-13.5). The prevalence of secondary infertility remained consistently higher than primary infertility across all survey years, as shown by non-overlapping confidence intervals throughout the survey period. Primary infertility has been declining from 2.7%(95%CI=2.3-3.1) in 2000 to 1.6% (95% CI=1.4-19) in 2024/25; and secondary infertility declined from 14.8% (95% CI=14-15.7) in 2000 to 12.3% (95%CI=11.5-13.1) in 2016. Except in the 2000 survey year the trend of secondary and total infertility was similar with overlapped confidence interval (Figure 1)

**Figure 1:**
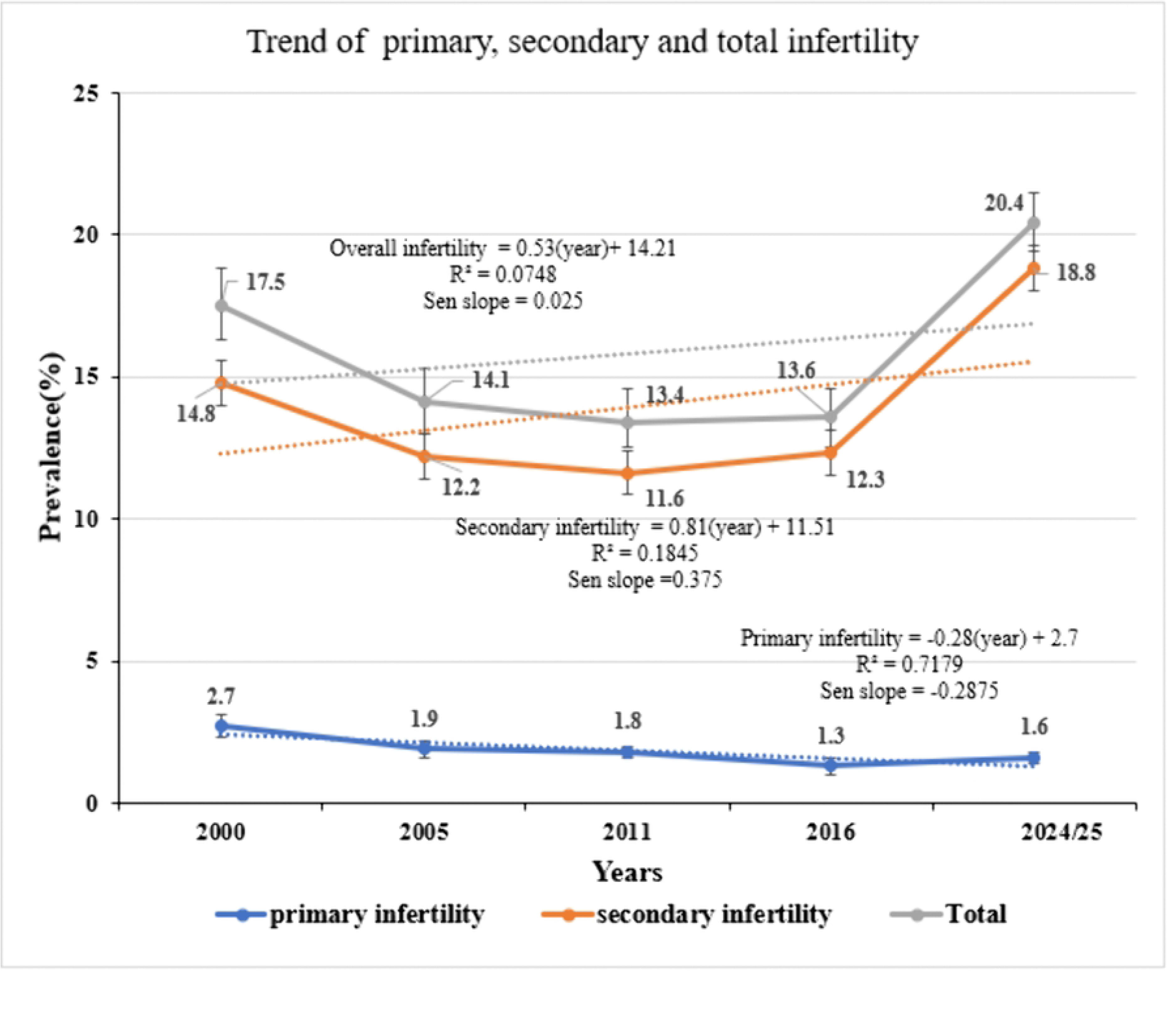
Trends of primary and secondary infertility among women in Ethiopia ,2000-2024/25.

The Sen’s slope estimated a reduction in primary infertility of −0.2875 percentage points per year across the survey year (95% CI = −0.8 - 0.3). The lack of strong evidence for a monotonic trend in primary infertility is confirmed by the confidence interval enclosing zero. The Secondary infertility Sen’s slope value showed on average per calendar years increment was 0.375 percentage point (95%CI= −2.6 - 6.5), which indicate nonmonotonic trend. The primary infertility linear regression model had significant explanatory power (R2 = 71.8), supporting the observed trend’s consistency. The linear adjustment yielded R^2^ value of 7.2% of total infertility and 18.5% of secondary infertility, suggesting slightly greater temporal coherence for secondary infertility than total infertility (Figure 1)

The Mann Kandell test showed that there was declining trend in primary infertility, but it is not significant with the tau value (τ = −0.8) and (a P value of 0.09). On the other hand, the trend of secondary infertility among women in the age group 20-49 in five rounds of DHS survey increased but it was not significant with a tau value of (τ=0.2) and (P value=0.8). This result also showed that the pattern of total infertility was not progressively increasing or decreasing which decrease in 2011, slight change in 2016, then increase in 2024/25. This indicates no monotonic trend of overall infertility (τ=0.2, p=1) (Table 3). This result, which suggests an upward trend in secondary infertility and a declining trend in primary infertility that did not reach the conventional threshold of statistical significance, is nearly in line with the general pattern seen in the linear regression.

**Table 3:**
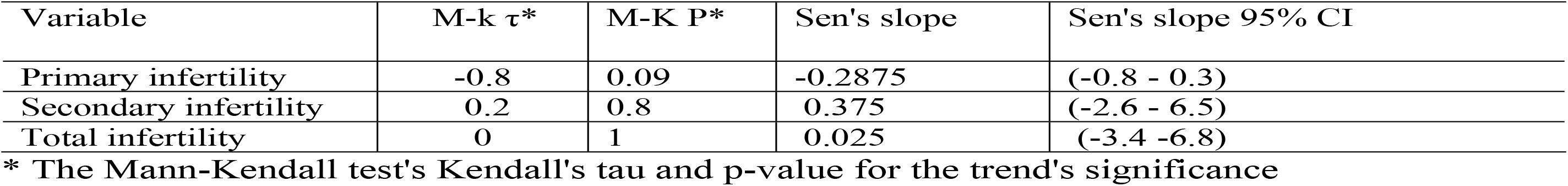
Trend of primary and secondary infertility using the Mann-Kendall test.

| Variable | M-k τ* | M-K P* | Sen's slope | Sen's slope 95% CI |
|---|---|---|---|---|
| Primary infertility | -0.8 | 0.09 | -0.2875 | (-0.8 - 0.3) |
| Secondary infertility | 0.2 | 0.8 | 0.375 | (-2.6 - 6.5) |
| Total infertility | 0 | 1 | 0.025 | (-3.4 -6.8) |

\* The Mann-Kendall test's Kendall's tau and p-value for the trend's significance

#### Trends in infertility by different sociodemographic factors

The prevalence of primary and secondary infertility in this study varied across different sociodemographic factors. There was regional variation in the prevalence of both types of infertility.

The prevalence of primary infertility ranged from 4.7% (95% CI=3.2-6.9) in Afar in 2000 to 0.8% (95% CI=0.4-1.8) in Tigray and Southern Nations, Nationalities, and Peoples Region (SNNPR) in 2016. In 2000, the highest prevalence of primary infertility was noted in Afar (4.7%, 95% CI=3.2-6.9), in Gambela (4.3%,95% CI=2.5-6), and in Addis Ababa (4.3%, 95% CI=26.6-5.9). By 2005, Gambela recorded a prevalence of (4.3%, 95% CI=2.7-6.8) followed by Harari at (3.5%, 95% CI= 2-6). In 2011, the rate varied further, with Dire Dawa at (3.3%,95%CI= 2-5.3) and Addis Ababa at (2.7%, 95% CI= 1.5-4.6). By 2016, the prevalence continued to vary, with Addis Ababa reported (2.6%, 95% CI= 1.5-4.5) and Dire Dawa (2.1%, 95% CI= 1.1-3.9). By the 2024/25 survey year high prevalence of primary infertility was recorded in Addis Ababa (4.3%, 95% CI=2.9-6.3) and Dire Dawa (2.8%, 95% CI=1.6-4.7). Primary infertility was consistently higher than the national prevalence in Addis Ababa and Dire Dawa in five rounds of survey (Figure 2).

**Figure 2:**
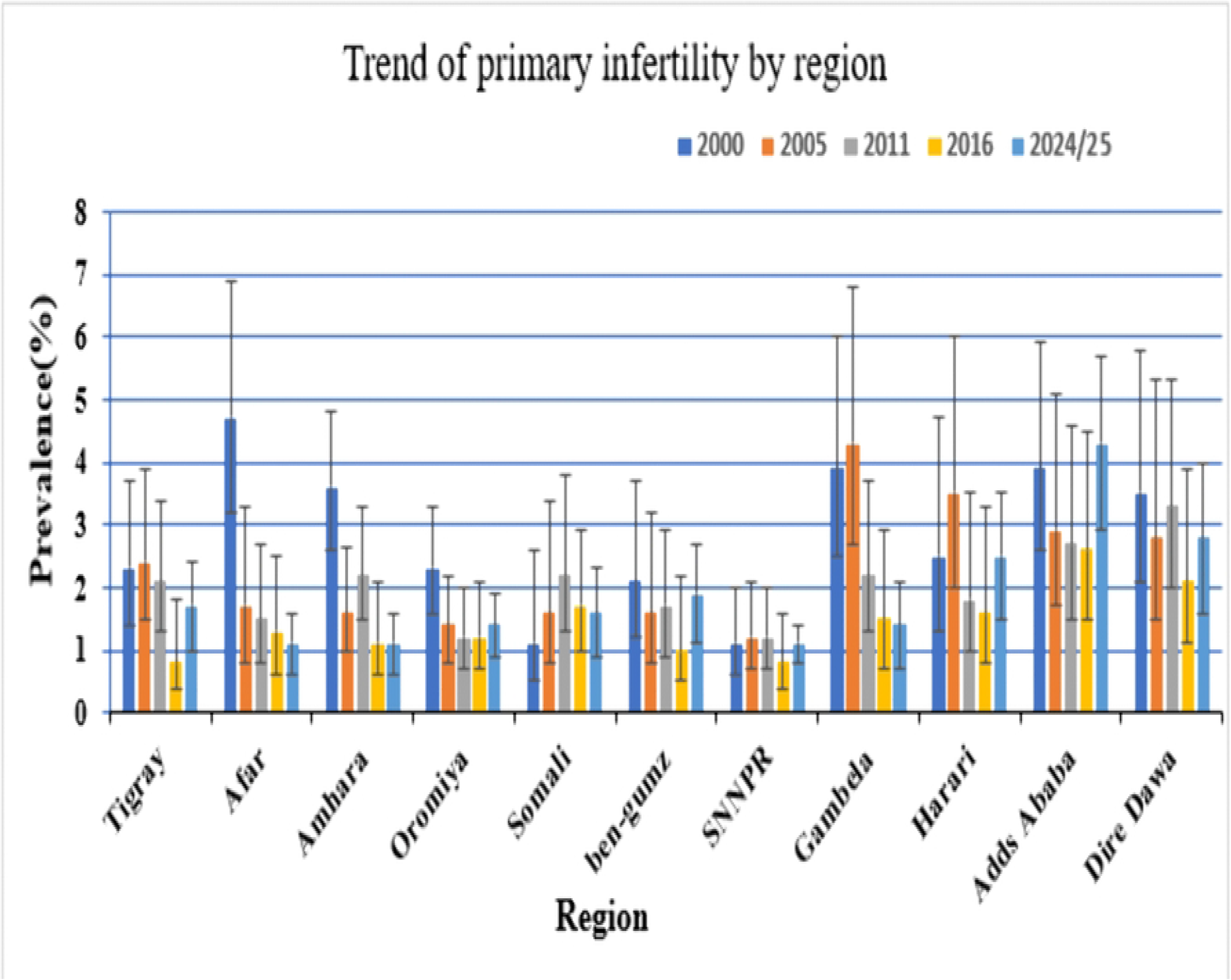
Trends of primary infertility among women by regions in Ethiopia, 2000-2024/25.

Secondary infertility in 2000 and 2005 peaking at Afar with prevalence of (27.6% ,95%CI=23.5-32.1) and (32.5%, 95% CI= 28.2-37.1), Somali with prevalence of (25.5%, 95% CI=21.6-29.8) and (22%, 95% CI=18.2-26.3) respectively. In 2011, the higher prevalence was (17%, 95% CI=13.5-21.1) in Addis Ababa, and (16%, 95% CI=13.3-18.9) in Afar. In 2016, the higher prevalence of secondary infertility was recorded in Addis Ababa (20.4%, 95% CI=16.7-24.7), Dire Dawa (15.8%, 95% CI=12.5-19.8), Somali (15.5%, 95% CI=13-18.3), and Gambela (15.2%, 95% CI=12.3-18.6) respectively. In 2024/25 the high prevalence of secondary infertility was record in Dire Dawa (24.9%, 95% CI=20.9-29.3), Addis Ababa (24.6%, 95% CI=20.9-28.8), and Oromia (22.8%, 95% CI= 20.3-25.5) (Figure 3).

**Figure 3:**
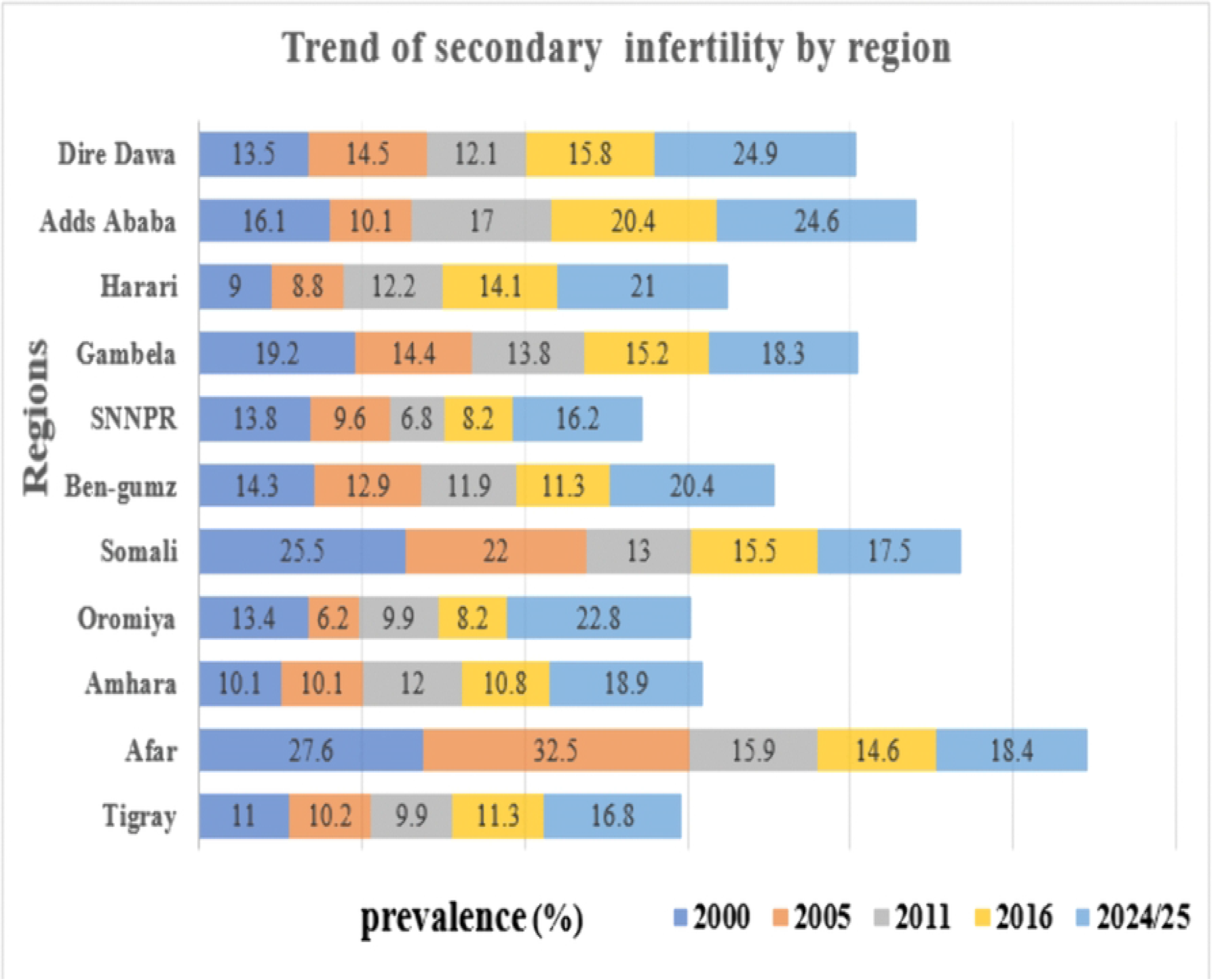
Trends of secondary infertility among women by regions in Ethiopia, 2000-2024/25.

Women in the younger age group had a higher prevalence of primary infertility, while a higher rate of secondary infertility was reported among older-age-group women. Infertility in different age group slightly decreased or steady pattern in primary infertility while increased in secondary infertility in recent survey year in older age group women. Secondary infertility was higher than primary infertility across all age groups throughout all survey years (Figure 4).

**Figure 4:**
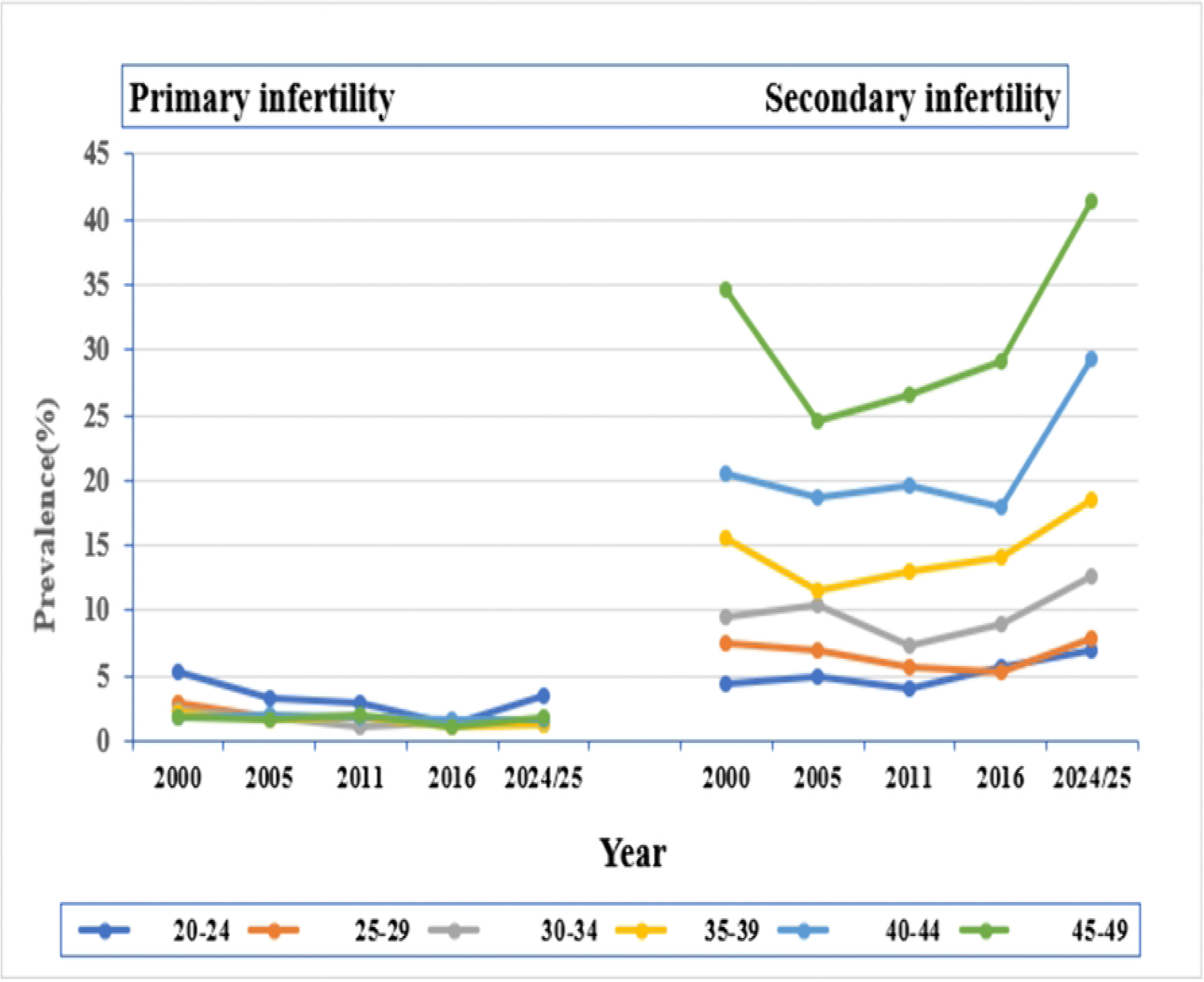
Trends of primary and secondary infertility among women by age in Ethiopia,2000-2024/25.

Primary infertility in urban areas decreased from (4.7%, 95% CI=3.7-5.9) in 2000 to (2.5%, 95% CI=2-3.1) in 2024/25 while it was gradually decreased from (2.2%, 95% CI=1.9-2.6) in 2000 to down to (1.2%, 95% CI=1-1.5) in 2024/25 in rural Ethiopia. Except in the 2024/25 survey year secondary infertility in rural Ethiopia decreased from (14.8%, 95% CI=13.9-15.8) in 2000 to (10.3%, 95% CI=9.5-11.1) in 2016. The trend of secondary infertility in urban areas increased form (15%, 95%CI=13.1-17.1) in 2000 to (21.8%,95% CI=20.3-23.4) in 2024/25. The prevalence of both types of infertility was consistently higher in urban Ethiopia in all survey years (Figure 5). Women with higher education had a higher rate of both primary and secondary infertility. Both primary and secondary infertility prevalence fluctuated due to different reproductive and behavioral factors. Women who lived with a partner had a high prevalence of both primary and secondary infertility in all survey years except the 2005 survey year. Those exposed to media had a higher prevalence of both primary and secondary infertility throughout all survey years. Trend in primary and secondary infertility by sociodemographic, lifestyle and reproductive characteristics data of women were provided as a supplementary table (S4: )

**Figure 5:**
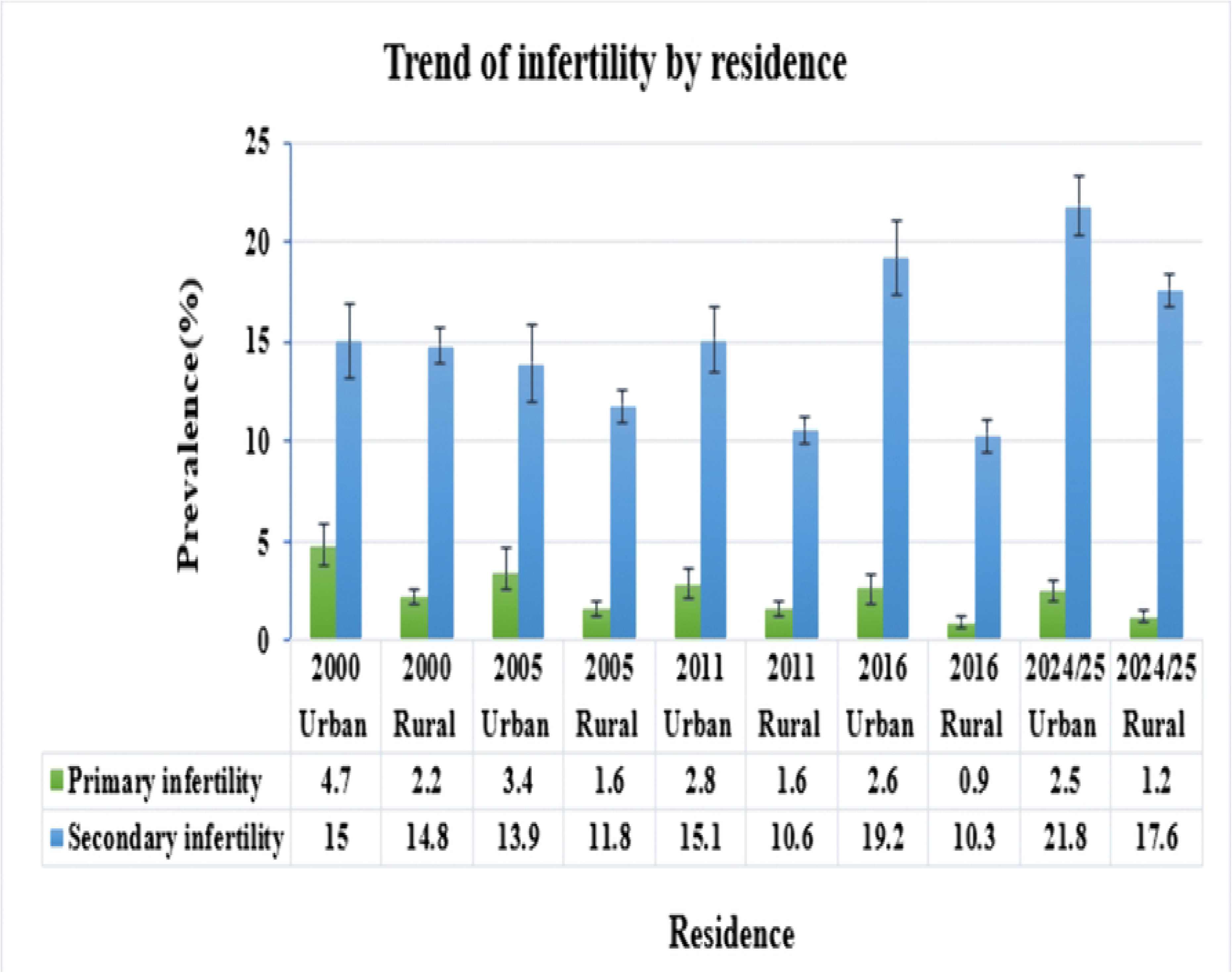
Trends of infertility among women by residence in Ethiopia ,2000-2024/25.

### Factors associated with infertility

The odds of adjusted primary infertility was lower in 2011,2016 and 2024 compared with 2000, (AOR)=0.7,95%CI=0.5-0.9),(AOR=0.6,95%CI=0.5-0.8),(AOR=0.6,95%CI=0.5-0.8); and the adjusted odds of secondary infertility was lower in 2005,2011 and 2016 compared with 2000, (AOR= 0.4,95% CI=0.3-0.6), (AOR=0.3,95% CI=0.2-0.4) and (AOR=0.3,95% CI=0.2-0.5) respectively.

Factors significantly associated with primary infertility based on Multilevel logistic regression model were women age >=25 years (AOR =0.3, 95% CI=0.2-0.6), educational level (AOR =1.7 ,95%CI=1.3-2.4), number of unions(AOR=2.3,95%CI=1.9-2.7), media exposure(AOR=1.6,95% CI=1.3-1.9),ever had terminated pregnancy(AOR=1.5,95% CI=1.2-1.8) ,Residence (AOR=0.7, 95%CI=0.5-0.9). and region ((SNNPR, AOR=0.7,95% CI=0.5-0.9), (Addis Ababa, AOR=1.6,95%=1.1-2.4)). While secondary infertility has been significantly associated with women age of 45-49 (AOR=5.4, 95%CI=3.5-8.3),husband age of 60+ (AOR=1.9,95%CI=1.3-2.9), Religion ((Muslim, AOR= 1.4,95%CI=1.2-1.7, (Others, AOR=1.7, 95% CI=1.1-2.4)), body mass index (AOR=0.8, 95% CI=0.6-0.9),more than one number of unions(AOR=1.6,95%CI=1.4-1.8), ever had terminated pregnancy(AOR=1.8, 95% CI=1.5-2.1), husband has another wife (AOR= 1.3,95% CI= 1.1-1.5) and region((Afar,AOR=9.5,95%CI=6.2-14.5),(Somali,AOR=19,95%CI=10.9-33.1),(Ben gumZ, AOR= 1.4, 95%CI= 1.1-1.9),(Gambela,AOR=1.7,95%CI=1.2-2.5),(Harari, AOR= 2.0, 95% CI= 1.3-3.1), (Addis Ababa, OR=1.5, 95% CI=1.1-2.2) and (Dire Dawa, AOR=2.4,95% CI=1.5-3.6)) (Table 4).

**Table 4:** Multilevel logistic regression model of factors associated with primary and secondary infertility in Ethiopia, 2000-2024/25.

| **Variables** | **Primary infertility** |  |  |  | **Secondary infertility** |  |  |  |
|  | **Model 1** | **Model 2** | **Model 3** | **Model 4** | **Model 1** | **Model 2** | **Model 3** | **Model 4** |
|  |  | AOR (95%CI) | AOR (95%CI) | AOR (95%CI) |  | AOR (95%CI) | AOR (95%CI) | AOR (95%CI) |
|---|---|---|---|---|---|---|---|---|
| **Survey years** |  |  |  |  |  |  |  |  |
| 2000 | - | - | 1 | 1 | - | - | 1 | 1 |
| 2005 | - | - | 0.6(0.5-0.8) | 0.7(0.5-1.1) | - | - | 0.4(0.3-0.5) | 0.4(0.3-0.6) ** |
| 2011 | - | - | 0.7(0.5-0.9) | 0.7(0.5-0.9) * | - | - | 0.3(0.2-0.4) | 0.3(0.2-0.4) ** |
| 2016 | - | - | 0.5(0.4-0.7) | 0.6(0.5-0.8) * | - | - | 0.2(0.1-0.3) | 0.3(0.2-0.5) ** |
| 2024/25 | - | - | 0.5(0.4-0.6) | 0.6(0.5-0.8) ** | - | - | 0.8(0.6-1.1) | 1.0(0.8-1.3) |
| **Age in years** |  | - |  |  |  | - |  |  |
| 20-24 | - | 1 | - | 1 | - | 1 | - | 1 |
| 25-29 | - | 0.5(0.4-0.6) | - | 0.3(0.3-0.6) ** | - | 0.9(0.7-1.3) | - | 0.9(0.6-1.3) |
| 30-34 | - | 0.4(0.3-0.5) | - | 0.3(0.2-0.4) ** | - | 1.1(0.8-1.5) | - | 0.9(0.6-1.3) |
| 35-39 | - | 0.3(0.2-0.4) | - | 0.3(0.2-0.4) ** | - | 1.1(0.8-1.5) | - | 0.8(0.6-1.2) |
| 40-44 | - | 0.3(0.2-0.5) | - | 0.3(0.2-0.4) ** | - | 1.9(1.4-2.7) | - | 1.4(0.9-2.1) |
| 45-49 | - | 0.3(0.2-0.4) | - | 0.2(0.1-0.4) ** | - | 7.3(5.1-10.5) | - | 5.4(3.5-8.3) ** |
| **Husband age** |  |  | - |  |  |  |  |  |
| 20-29 | - | 1 | - | 1 | - | 1 |  | 1 |
| 30-39 | - | 0.9(0.7,1.1) | - | 0.8(0.7-1.1) | - | 0.8(0.6-1.1) | - | 0.8(0.6-1.1) |
| 40-49 | - | 0.8(0.6-1.1) | - | 0.7(0.5-1.1) | - | 0.8(0.7-1.2) | - | 0.9(0.7-1.4) |
| 50-59 | - | 1.1(0.8-1.5) | - | 1.2(0.8-1.7) | - | 1.1(0.8-1.5) | - | 1.2(0.8-1.7) |
| 60+ | - | 1.3(0.9-1.8) | - | 1.4(0.9-2.1) | - | 1.6(1.1-2.3) | - | 1.9(1.3-2.9) * |
| **Religion** |  |  | - |  |  |  |  |  |
| Orthodox | - | 1 | - | 1 | - | 1 |  | 1 |
| protestant | - | 0.9(0.7-1.1) | - | 1.1(0.9-1.5) | - | 1.2(1-1.3) | - | 1.1(0.9-1.4) |
| Muslem | - | 1.1(0.9-1.2) | - | 1.1(0.9-1.4) | - | 2.4(2.1-2.8) | - | 1.4(1.2-1.7) ** |
| Others |  | 1.1(0.7-1.6) | - | 1.1(0.7-1.8) | - | 1.9(1.4-2.5) |  | 1.7(1.1-2.4) * |
| **Education level** |  |  |  |  |  |  |  |  |
| No education | - | 1 | - | 1 | - | 1 |  | 1 |
| Primary | - | 1.1(0.9-1.3) | - | 1.1(0.9-1.3) | - | 0.8(0.7-0.9) | - | 0.7(0.6-1.1) |
| Secondary | - | 1.5(1.2-1.9) | - | 1.3(0.9-1.7) | - | 1.1(0.9-1.4) | - | 1.1(0.8-1.3) |
| Higher | - | 2.1(1.6-2.8) | - | 1.7(1.3-2.4) * | - | 1.6(1.3-2.1) | - | 1.2(0.9-1.7) |
| **Marital status** |  |  |  |  |  |  |  |  |
| Married | - | 1 | - | 1 | - | 1 |  | 1 |
| Living to partner | - | 2(1.5-2.5) | - | 2(0.9-2.5) | - | 1.3(0.9-1.7) | - | 1.2(0.8-1.8) |
| **Currently work** |  |  |  |  |  |  |  |  |
| No | - | 1 | - | 1 | - | 1 |  | 1 |
| Yes | - | 1.2(1.1-1.4) | - | 1.1(0.9-1.3) | - | 1.1(0.9-1.2) | - | 1.1(0.9-1.2) |
| **Body mass index** |  |  |  |  |  |  |  |  |
| Underweight | - | 1 | - | 1 | - | 1 |  | 1 |
| Normal weight | - | 0.9(0.7-1.1) | - | 0.9(0.7-1.1) | - | 0.7(0.6-0.9) | - | 0.8(0.6-0.9) * |
| Overweight | - | 1.4(1.1-1.8) | - | 1.4(0.9-1.9) | - | 1.1(0.8-1.3) | - | 1.1(0.8-1.4) |
| Obese | - | 0.8(0.6-0.9) | - | 0.9(0.7-1.1) | - | 1.2(1.1-1.4) | - | 0.9(0.7-1.1) |
| **Number of unions** |  |  |  |  |  |  |  |  |
| Once | - | 1 | - | 1 | - | 1 |  | 1 |
| More than once | - | 2.4(2.1-2.8) | - | 2.3(1.9-2.7) ** | - | 1.5(1.3-1.7) | - | 1.6(1.4-1.8) ** |
| **Media exposure** |  |  |  |  |  |  |  |  |
| No | - | 1 | - | 1 | - | 1 |  | 1 |
| Yes | - | 1.7(1.5-2.0) | - | 1.6(1.3-1.9) ** | - | 0.7(0.6-0.8) | - | 1.1(0.9-1.2) |
| **Terminated pregnancy** |  |  |  |  |  |  |  |  |
| No | - | 1 | - | 1 | - | 1 |  | 1 |
| Yes | - | 1.5(1.2-1.7) | - | 1.5(1.2-1.8) ** | - | 1.8(1.6-2.1) | - | 1.8(1.5-2.1) ** |
| **Co-wives** |  |  |  |  |  |  |  |  |
| No | - | 1 | - | 1 | - | 1 |  | 1 |
| Yes | - | 1.3(1.1-1.6) | - | 1.4(0.9-1.7) | - | 1.5(1.3-1.8) | - | 1.3(1.1-1.5) * |
| **Residence** |  |  |  |  |  |  |  |  |
| Urban | - | - | 1 | 1 | - | - | 1 | 1 |
| Rural | - | - | 0.5(0.4-0.6) | 0.7(0.5-0.9) ** | - | - | 1.3(1.1-1.6) | 1.1(0.9-1.3) |
| **Region** |  |  |  |  |  |  |  |  |
| Tigray | - | - | 1 | 1 | - | - | 1 | 1 |
| Affar | - | - | 0.9(0.7-1.3) | 1.1(0.7-1.5) | - | - | 9.7(6.6-14.2) | 9.5(6.2-14.5) ** |
| Amhara | - | - | 1.1(0.8-1.5) | 1.1(0.8-1.5) | - | - | 0.7(0.6-0.9) | 0.8(0.6-1.1) |
| Oromia | - | - | 0.8(0.6-1.1) | 0.9(0.6-1.2) | - | - | 0.9(0.7-1.1) | 1.0(0.7-1.2) |
| Somali | - | - | 0.8(0.6-1.2) | 1.1(0.7-1.6) | - | - | 20(11.8-33.4) | 19(10.9-33.1) ** |
| Ben-gumz | - | - | 0.9(0.7-1.4) | 0.9(0.7-1.4) | - | - | 1.2(0.9-1.6) | 1.4(1.1-1.9) * |
| SNNPR | - | - | 0.6(0.4-0.8) | 0.7(0.5-0.9) * | - | - | 0.7(0.5-0.8) | 0.8(0.6-1.1) |
| Gambela | - | - | 0.8(0.5-1.3) | 0.7(0.4-1.3) | - | - | 1.4(1.1-2.1) | 1.7)1.2-2.5) * |
| Harari | - | - | 1.3(0.8-1.9) | 1.2(0.7-1.9) | - | - | 1.8(1.2-2.7) | 2.0(1.3-3.1) * |
| Addis Ababa | - | - | 1.5(1.1-2.2) | 1.6(1.1-2.4) * | - | - | 1.5(1.1-2.1) | 1.5(1.1-2.2) * |
| Dire Dawa | - | - | 1.3(0.8-2.1) | 1.3(0.8-2.1) | - | - | 2.4(1.6-3.5) | 2.4(1.5-3.6) ** |

AOR: Adjusted Odd Ratio, CI: Confidence Interval; \*: Significant at P value <0.05, \*\*: Significant at p value <0.001, 1: Reference

Model-4 was the superior model for both primary and secondary infertility, according to the multi-level model fit statistical data, because it had a greater log-likelihood value and a lower Akaike Information Criterion (AIC) and Bayesian Information Criterion (BIC) (Table 5)

**Table 5:** Measures of variation and model fit statistics of infertility among women in EDHS, 2000-2024/2025.

| **Characteristics** | **Primary infertility** |  |  |  | **Secondary infertility** |  |  |  |
|  | **Model 1** | **Model 2** | **Model 3** | **Model 4** | **Model 1** | **Model 2** | **Model 3** | **Model 4** |
|---|---|---|---|---|---|---|---|---|
| **Random effect** |  |  |  |  |  |  |  |  |
| **ICC (%)** | 12 | 10.5 | 15 | 14.7 | 14 | 12 | 14.6 | 14.7 |
| **Model fit statistics** |  |  |  |  |  |  |  |  |
| **Log-likelihood** | -4841.1 | -4562.9 | -3961.5 | -3759.7 | -6044.6 | -5254.4 | -4674.7 | -4209.4 |
| **AIC** | 9686.3 | 9177.9 | 7957.1 | 7601.3 | 12093.2 | 10560.8 | 9383.5 | 8500.7 |
| **BIC** | 9703.9 | 9407.9 | 8105.6 | 7959.5 | 12107.6 | 10748.5 | 9504.2 | 8791.8 |
| **p-value** | <0.001 | <0.001 | <0.001 | <0.001 | <0.001 | <0.001 | <0.001 | <0.001 |

Note: EDHS: Ethiopian Demographic and Health Survey, AIC: Akaike Information Criterion, BIC: Bayesian Information Criterion, ICC: Intra-class Correlation Coefficient

## Discussions

This study aimed to establish the trend and determinants of infertility among married women in Ethiopia using the EDHS data from 2000 to 2024/25. In the current study primary infertility declined by 40% in 2024/25 compared with the 2000 survey year but it did not indicate a monotonic trend from 2000 to 2024/25. The Mann-Kendall test results support this finding in five rounds of surveys (τ = −0.8, P = 0.09). This is in line with other studies based on demographic methods [3, 37]. Primary infertility prevalence has been significantly declining in recent years, specifically from 2011 to 2024/25. This slow decrease in primary infertility in recent years could be due to potential improvements in reproductive health awareness and availability of Assisted Reproductive Technology (ART). A reduction in child-seeking behavior may also reduce the prevalence of primary infertility [31]. This is consistent with analysis of 277 health surveys [31]; and studies in the United States [46], Uganda [12] and India [3]. This finding highlight that there is a slight decline in the trend of primary infertility in Ethiopia in recent years.

The prevalence of secondary infertility significantly decreased from 14.8% in 2000 to 12.3% in 2016, then non significantly increased to 18.8% in 2024/25. These highlight a fluctuating pattern of secondary infertility over five rounds of surveys. This finding is similar to others Demographic and Health analyses findings [37]. The increasing trend of secondary infertility in recent years (τ=0.2, P=0.8) could be due to different factors including infection, quality of health services, especially reproductive health, and a decline in fertility related to an increase in age. This is similar to the slight increasing trend of secondary infertility in four rounds of family health surveys in India [3]. But this finding is not consistent with studies in Uganda, which show that the prevalence of secondary infertility is almost the same in three survey years [12] . The difference could be because of variation in access and quality in reproductive health service including; infertility treatment, study period difference, variation in population number, difference in cultural belief and practice, disparity in demographic factors and difference in governmental policy. This finding shows that, unlike primary infertility, secondary infertility has increased in recent years.

The pooled prevalence of infertility based on five rounds of surveys was 6.6%, which is similar to the pooled prevalence of infertility in Uganda based on three rounds of the Demographic and Health Survey(DHS) (6.4%) [12] and other DHS reports among 16 countries [37]. In this study the pooled prevalence of primary infertility was 1.8% (95% CI= 1.4-2.2) lower than pooled prevalence of secondary infertility (11.5%,95% CI= 9.4-13.5). This is similar to the other study using DHS data based on the demographic method among 190 countries, which show that prevalence of secondary infertility was 10.5%(95% CI= 9.5-11.7) and higher than primary infertility (1.9%, 95% CI=1.7-2.2%) [31]. Secondary infertility pooled prevalence in this study was comparable with the World Health Organization pooled prevalence estimate for the African region of 16.4%(95% CI=10-25.7) in 2021 [1]. This shows the significant portion of women in Ethiopia affected by primary and secondary infertility, and secondary infertility was consistently higher than primary infertility across all survey years. The possible explanation for the higher prevalence of secondary infertility than primary infertility may be due to advancing age, reproductive tract infections, and complications related to pregnancy.

In the current study, several individual-and community-level factors were significantly associated with both primary and secondary infertility. To account for the individual-and community-level factors, a multilevel analysis method was applied. Our analysis revealed that women’s age, educational level, number of unions, media exposure, having ever experienced a terminated pregnancy, residence and region were significantly associated with primary infertility.

Women aged 25-44 had about 70% fewer, and women aged 45-49 had 80% fewer odds of primary infertility, respectively, compared with women aged 20-24. This is in line with other studies [31, 35, 36, 47–49]. Despite fertility decline as age increases, this finding indicates that older women have lower odds of primary infertility. This contrary relationship observed here may be due to lower marriage duration and delay having children among younger women, and reporting infertility early in the union according to the demographic definition of infertility. This may also due to younger women facing more challenges, and conditions that lead to infertility, such as lifestyle factors and societal and psychological factors [50]. But this finding contradicts with other studies conducted in Uganda using DHS data [12] and in the United States [51]. The differences could be due to differences in study participant age groups, differences in age at marriage, differences in marital duration, and the definition of infertility used in the studies. This finding highlights that primary infertility can also happen among young women.

We found women with a higher education level had 1.7-folds higher odds of primary infertility compared with those who were not educated. Other studies from different parts of the world support similar findings [3, 18, 47, 52–57]. Later marriage or later attempts to have children, expectation of society, and lifestyle choice, may be the reason for higher prevalence among higher educated women. Research shows that higher education may face different expectations from society regarding family size, desire for children, timing, and the role of women in society, which can influence decision on when to start a family [58]. This association could also be related to fertility intention; a study in Ethiopia on fertility intention shows that women with low education status were more likely to intend to have children fertility compared with women education status [59]. A multi-level analysis in sub-Saharan Africa reports a high level of family desire among women with a low level of Education [60]. This finding indicates that awareness -creation on lifestyle modification, and other sociodemographic factors is important even for women at a higher education level.

After controlling for the covariates, women who are in more than one marital union had 2.3-fold odds of primary infertility compared with women who have one union. This is consistent with facility-based studies conducted in Ethiopia [17, 61] and other studies based on DHS data [34, 36, 62].This finding might be attributed to engaging in multiple unions and the risk of sexually transmitted infections because of multiple sexual partners. Variation in lifestyle factors may also be another reason that could affect fertility among women with more than one number of unions.

The current study shows that media exposure significantly increased the odds of primary infertility by 60% compared with non-exposed married women. Media exposure in this study incorporated listening to radio, reading magazines, and watching television. This association could be related to the fact that women who were exposed to media were better educated and more exposed to lifestyle factors affecting fertility, which in turn increase primary infertility. A study on the association of television and radio with reproductive behavior among half a million women in 48 developing countries, based on DHS data, shows that media exposure increases noticeably in developing countries. This increases the level of contraceptive prevalence and the declining rate of fertility by exposing women to the characteristics of modern life rather than traditional attitudes toward marriage and family [63]. This finding contradicts other literature in India showing women who are exposed to media have lower odds of primary infertility compared with unexposed women [64]. The difference could be related to time period variation, difference in sample size, and sociodemographic variation among the study population.

History of terminated pregnancy among married or cohabiting women in this study increased the odds of primary infertility by 50% compared with women who had no history of terminated pregnancy. This is consistent with other studies [65, 66]. Complications related to unsafe termination of pregnancy, especially reproductive organ infection, may be the possible reason for the higher prevalence. Studies reveal that complications associated with unsafe termination of pregnancy, including pelvic inflammatory disease and intrauterine scar, are related to a high prevalence of infertility [67]. This finding indicates that standard procedures in clinical settings are important to prevent the risk of primary infertility by avoiding complications and infection associated with unsafe termination of pregnancy.

Women living in the rural parts of Ethiopia had 30% lower odds of primary infertility compared with women living in urban areas. In addition, the odds of primary infertility were 60% times higher among women in Addis Ababa compared with women in the Tigray region. This could be because of differences in lifestyle factors like stress, diet, and substance use; environmental factors like pollution and chemical exposure in more urbanized areas like Addis Ababa. Age at marriage, duration of marriage, and type of marital status could also be the reason for the differences. According to the EDHS report, women in urban areas marry at older ages compared with their rural counterparts [43, 44] . This finding is in line with other studies conducted in India [3], Bangladesh [47] and China [57]; and secondary data analysis using DHS data among 16 countries [38]. But this finding is different from the studies done in Ethiopia [35] , Mongolia [68], and Uganda [12]. This difference could be because difference in the measurement of infertility, sample size, availability of infertility treatment and difference in context.

Women in Southern Nations, Nationalities, and Peoples Region (SNNPR) had 30% lower odds of primary infertility compared with women in Tigray region. The difference in primary infertility between these two regions may be due to variations in the age at marriage and other sociodemographic factors, like education level. The sample size difference could be the other possible explanation since Tigray have lower participants compared with SNNPR. The difference in environmental and occupational exposure makes a difference in the risk of primary infertility [69, 70]. In multilevel analysis, the Intra-Cluster Coefficient (ICC) of the model indicates that about 15% of variation in infertility was due to differences between communities or clusters. Women with similar sociodemographic or other individual factors may be affected differently because of their geographical location.

Factors significantly associated with secondary infertility were women’s age, husband’s age, religion, body mass index, number of unions, ever having terminated a pregnancy, husband having another wife, and region.

For secondary infertility, this study underscored age as a significant factor, with older women demonstrating higher odds. The odds of secondary infertility among women aged 45-49 were 5.4 times higher compared with married women aged 20-24. This is in line with other studies [31, 35, 38, 49, 71]. This association may be due to as age increases the physiological system and anatomical structure alter and the risk of chronic disease also increases. Studies show that the underlying mechanism of the association between increasing age and infertility is, as age increases, egg production declines, making conceiving more difficult and increasing the risk of endometriosis, leiomyomata, and tubal disease [7, 72, 73]. Reports reveal that age-related infertility becomes common because of different factors, including lack of awareness about fertility decline as age increases and delaying pregnancy related to different factors [73]. Other reviews on knowledge about the impact of age on fertility mention that even highly educated populations lack understanding about decreasing fertility as age increases [74]. This finding highlight infertility treatment facility had better to responsive to women age and reproductive history.

About 2-time higher odds of secondary infertility were observed among women whose husbands were aged 60 years and above compared with women whose husbands were in the 20-29 age group. This is similar to research conducted using demographic methods among 16 countries, which shows that secondary infertility increases with increasing male age [38]. As the age of the male increases, the quality, volume, and motility of sperm decrease, which leads to a high prevalence of secondary infertility [73, 75]. A review paper on secondary infertility and the aging male shows that as the age of the man increases, it has an impact on sexual function, sperm parameters, and fertility, which results in poor fecundity and declining fertility [76] .As men age increase, the risk of medical illness also increases, which negatively affects sexual and reproductive function [73]. Research on reproductive axis aging and fertility in men also shows that increasing male age is associated with the hypothalamus-pituitary-testicular axis, which affects spermatogenesis [77]. From this finding, not only female age but also male age significantly increases infertility prevalence. Nevertheless, it needs further study by incorporating other male-related variables using EDHS data

Muslim and other religion followers in this study had 1.4 and 1.7 higher odds of lifetime infertility, respectively, compared with Orthodox Christianity followers. Studies in India recorded religion as one of the significantly associated factors of infertility [3, 56, 64]. This association could relate to variation in other sociodemographic factors like age at marriage, variation in access to fertility care, attitude about infertility and assisted reproduction among different religion. Attitudes about infertility and its determinants [56] and Infertility treatment, especially assisted reproductive technology, is significantly affected by people’s religious beliefs [78]. This needs further research, specifically using a qualitative approach to make clear how religious belief and infertility relate.

Normal-weight women had lower odds of secondary infertility compared with underweight women, with an adjusted odds ratio (AOR) of 0.8, indicating a 20% reduction in secondary infertility. This is in line with other studies which find the odds of secondary infertility are higher among underweight women compared with normal weight [35, 36]. Findings from a multi-country demographic and health survey in East Africa also report that undernourished women have higher odds of secondary infertility [79]. This could be related to normal weight and balanced nutrition make the balanced hormonal level which relate to reproductive function and ability to maintain pregnancy. This finding underscores the importance of addressing nutritional status and weight management in managing infertility.

As seen in primary infertility, having more than one union was significantly associated with secondary infertility, with an adjusted odds ratio (AOR) of 1.6. This is similar to other studies based on data from demographic and health surveys [3, 38]. This association may be due to women with more than one union being older than their counterparts, and fertility decreases as age increases. Women with more than one union also have an increased risk of infection, which affects women’s fertility [61].

The odds of secondary infertility among women who have a history of terminated pregnancy were 80% higher than the control group. This is in line with other studies [38, 65, 79, 80] Studies show that different reasons link infertility and terminated pregnancy, including cervical damage, infection, pelvic inflammatory disease, intrauterine adhesion, endometrial thinning, and psychological factors [67]. A study in a Sub–Saharan African country on the risk factors associated with unsafe abortion indicates that 70% had secondary infertility, with 43.3% having a history of unsafe abortion [81].

Women whose husbands have another wife had 1.3 higher odds of secondary infertility compared with women whose husbands have no other wife. Other studies support similar findings [62, 82]. This association could be because of increasing risk of infection and sexual transmitted diseases. Women also may face stress and emotional strain because of competition to gain attention from husband which affect fertility. A study on the consequences of infertility for women’s married lives shows that having co-wives is far more likely to be experienced by women who have experienced secondary infertility [83, 84]. A study in Gambia also shows that infertile women are found in polygamous marriages [82]. In low-income countries, individuals with infertility often experience different psychosocial problems, which usually leads to husbands leaving their wives and remarrying [85]. Infertile women frequently face societal pressure to encourage their husbands to remarry to have children and secure family lineage, which serves as a means to alleviate the household and societal challenge associated with infertility [86, 87].

Women living in Afar and Somali had higher odds of secondary infertility with a strong, significant association than women in Tigray. Respondents from Benishangul-Gumuz, Gambela, Harari, Addis Ababa, and Dire Dawa had higher odds of secondary infertility with a moderately significant association compared with women in Tigray. Regional variation in infertility exists according to a trend study in Global [1],Uganda [12],Bangladesh [47] and Burkina Faso [11]. This association could be due to variation in occupational and environmental exposure, lifestyle factors, and sociodemographic factors. According to the recent EDHS report, a higher number of polygamous marriages is recorded in Afar, Somali, Benishangul-Gumuz, and Gambela [45]. This may be associated with secondary infertility. A systematic review [88] and other studies show that environmental and occupational factors increase the risk of infertility [69, 70]. A study in Iran also states that residents in regions with hot weather have increased odds of infertility [16]. Variation in access to and interest in information related to infertility and its treatment makes a difference in infertility among different regions [89].This finding underlines that secondary infertility varied across regions and unveils inequalities in reproductive services, which helps in targeted intervention.

### Study strength and weakness

This study has numerous strengths that increase its relevance and utility, including using large-scale, standardized five-round population-based survey data in Ethiopia, which helps to compare with other countries. This study is the first in Ethiopia to examine trend and multilevel determinants of infertility using pooled data from five rounds of demographic and health surveys, that can show how infertility have changed over time. This gives an overview or insight of the national and regional level and important determinants of both primary and secondary infertility. The previous studies in Ethiopia were based on either clinical or epidemiological approach which may misclassify fertile women as infertility. We estimate total, primary and secondary infertility accurately using detailed methodological and analytical information, and clearly defining the numerator and denominator which is recommended by World Health Organization. We also specify the survey questions(variables) used to generate the infertility estimate. The application of multilevel analysis methods allows for a better understanding of individual- and community-level factors affecting infertility because the demographic and health survey data has nested characteristics. The findings of this study were generalized to the entire population of the country.

Despite the above strengths overestimation or underestimation of infertility prevalence could happen since the measurement was based on self-reporting and based on proxy definition to measure infertility including 5 years of non-use contraceptive without birth. The measurement of infertility was based on demographic approach which depend on assumption than medical test; subsequently, the actual biological infertility also may be misclassified. Important male factors contributing to infertility were overlooked because the study mainly focused on married women. The study did not establish a causal relationship despite using multiple years due to its cross-sectional nature.

### Implications

Action to respond the need of people with infertility is core part of sexual and reproductive health. Infertility is not affected only by the individual characteristics of women but also the setting in which they live. It also affects not only women’s ability to have a child and the desire to increase the number of children in the family, but it has negative psychosocial consequences and marital disruption, including having co-wives and increasing the number of sexual partners. A study in a Sub-Saharan African country showed that infertile women were exposed to polygamous marriage because the psychosocial problems associated with infertility led the husband to leave the wife and remarry. In this study, the trend of infertility varied by different individual- and community-level variables. The differences in infertility by sociodemographic factors could disclose inequality in reproductive services, which could help provide more targeted information, further assessment, prevention, and service provision based on variation, including geographic disparity. This finding is also important to open and strengthen infertility clinics in regions with higher odds of both primary and secondary infertility.

## Conclusions

Primary infertility prevalence has shown a non-significant decline, while secondary infertility prevalence has shown a non-significant increment over the past 25 years. This study shows primary infertility is lower in 2024 compared to 2000, while secondary infertility is not showing a significant difference. There is no monotonic trend in both type of infertility in the year between 2000 to 2024/25 and secondary infertility consistently higher than primary infertility across all survey years. The pooled prevalence of infertility in this study is comparable to that in the Sub-Saharan region, based on similar estimates. Both individual- and community-level factors were significantly associated with both primary and secondary infertility. This multilevel analysis finding suggest that the observed change in infertility prevalence driven by Sociodemographic reproductive, lifestyle, nutritional and community factors rather than reflecting a uniform national trend. Further research is needed to identify factors associated with regional variation in the prevalence of infertility. The high prevalence of primary infertility among young women, trends, and associated factors of male infertility, and the impact of infertility, especially on marital disruption, including having co-wives, also need further study.

## Recommendation

### For researcher

Sex stratified estimate of infertility prevalence is important. So, it is recommended to conduct a study on the trend of infertility among married men because this study looked at the trend of infertility among women.

Except husband age, male factors associated with infertility was not included in this study, so additional research based on demographic method including male factors is important.

Factors associated with regional variation of both primary and secondary infertility in Ethiopia need another research. Further prospective study at national level is important to assess the cause of infertility because DHS data is cross sectional which cannot establish causal relationship.

### For policymakers

Improving fertility care in different tiers of the health system in Ethiopia, considering regional and sociodemographic variation to encourage equitable access to infertility treatment and support services. Infertility affected substantial portion of women in Ethiopia, so policymakers and programmers should initiate and improve prevention, timely care, and evaluation of people with risk factors or difficulty having children. The federal ministry of health has to better incorporate infertility care into the existing primary health care package since significant factors associated with infertility in this study can be mitigated by primary health care. It is important to strengthen different maternal health care services, especially post abortion care. Incorporate infertility in reproductive health planning as an integral component of maternal health programs, considering prevention, assessment, counselling, treatment, and referral.

### Health care providers

Health care providers should emphasize the need for tailored interventions and health education on appropriate fertility age, better lifestyle, especially normal body weight, and the risks associated with the number of sexual partners and polygamous marriage.

It is better to consider the difference between primary and secondary infertility during service and counseling since the determinant of infertility vary.

Secondary infertility was consistently higher than primary infertility in this study, so health care providers should give better emphasis and provide assessment of both partners, prevent and treat reproductive infection, investigate relevant complications associated with previous pregnancy, and refer in a timely manner for further evaluation. Standard procedures and screening in the clinical setting are important to prevent the risk of infertility by avoiding complications and infections associated with reproductive health, specifically termination of pregnancy.

## Consent for publication

Not applicable

## Data Availability

No data was generated by this study. The following existing data sources were used: [Ethiopian Demography and Health survey] from [EDHS 2000 to EDHS 2024-25] available via [https://www.dhsprogram.com].

## Acknowledgment

The authors would be grateful to the major DHS center for sharing the data used in this study. We would like to thank Addis Ababa University and those individuals who are involved in this manuscript preparation.

## Supporting information captions

S1: Figure: Flow chart for primary infertility

S2: Figure: Flow chart for secondary infertility

S3: Figure: Analysis framework of multilevel analysis

S4: Table: Trend of primary and secondary infertility

## Author contributions

Conceptualization: Degemu Sahlu, Wubegzier Mekonnen, Samson Gebremedhin

Data curation: Degemu Sahlu

Formal analysis: Degemu Sahlu

Investigation: Degemu Sahlu, Wubegzier Mekonnen, Samson Gebremedhin, Delayehu Bekele

Methodology: Degemu Sahlu, Wubegzier Mekonnen, Samson Gebremedhin

Supervision: Wubegzier Mekonnen, Samson Gebremedhin, Delayehu Bekele

Writing -original draft: Degemu Sahlu, Wubegzier Mekonnen, Samson Gebremedhin

Writing-review and editing: Wubegzier Mekonnen, Samson Gebremedhin, Delayehu Bekele

